# Multivariate genomic analysis reveals distinct dimensions of cerebrovascular disease liability and their relevance to dementia

**DOI:** 10.64898/2026.12.15.26370538

**Authors:** Emma L. Anderson, Victoria Taylor-Bateman, Thomas Goddard, Charles Marshall, Andrew Grotzinger, Isabelle Foote

**Author notes:** **Corresponding author:** Emma L Anderson, 149 Tottenham Court Road, London W1T 7NF.

## Abstract

**Background:** Cerebrovascular pathology is present in approximately 80% of dementia cases at post-mortem, yet its genetic architecture remains poorly understood. We investigated whether different manifestations of cerebrovascular disease reflect shared or distinct genetic liabilities and examined their relevance to vascular dementia.

**Methods:** We applied genomic structural equation modelling (Genomic SEM) to genome-wide association study (GWAS) summary statistics of neuroimaging and clinical markers of cerebrovascular disease. Exploratory and confirmatory factor analyses characterised their shared genetic architecture. Multivariate GWAS, gene prioritisation and functional annotation identified associated loci and biological pathways. Two-sample Mendelian randomisation (MR) investigated relationships between established risk factors, the latent factors and dementia risk.

**Results:** Two moderately genetically correlated latent factors (r_g_ = 0.42) broadly reflected microvascular and macrovascular disease processes. Factor 1 (microvascular) comprised white matter hyperintensity volume, mean diffusivity, fractional anisotropy and white matter perivascular space burden. Factor 2 (macrovascular) comprised ischaemic stroke, intracerebral haemorrhage, intracranial aneurysm and hippocampal perivascular space burden. Multivariate GWAS identified eight independent genome-wide significant loci for Factor 1 (microvascular) and one for Factor 2 (macrovascular), including two associations not previously identified at genome-wide significance in the contributing univariate GWAS. Gene prioritisation implicated mechanisms involving vascular integrity, ion transport, extracellular matrix regulation and neuronal signalling, highlighting CACNB2 and LAMC1. MR analyses supported effects of elevated blood pressure on both factors, with additional evidence supporting associations of genetic liability to heart failure, atrial fibrillation, smoking initiation and lower educational attainment with Factor 2 (macrovascular). Genetic liability to Factor 1 (microvascular) was associated with increased vascular dementia risk, with little evidence of an association with Alzheimer’s disease. Only one independent genetic instrument was available for Factor 2 (macrovascular), limiting its investigation as an exposure in MR analyses.

**Conclusions:** Modelling shared genetic influences across complementary markers of cerebrovascular disease reveals biologically distinct yet genetically overlapping dimensions of disease liability. Our findings highlight the potential of multivariate endophenotype-based approaches to advance genetic discovery and uncover the biological mechanisms underlying vascular dementia that may otherwise be obscured by heterogeneous clinical diagnoses.

## Introduction

Around 80% of all dementia cases show evidence of cerebrovascular pathology at post-mortem^1^, yet vascular dementia remains largely understudied in comparison with Alzheimer’s disease^2^. The genetics of cerebrovascular disease are also poorly understood. To date,the largest genome-wide association study of Alzheimer’s disease identified 127 risk loci, including 48 novel loci, in a multi-ancestry analysis of over 183,000 clinical or proxy cases and 2.6 million clinical or proxy controls^3^. In comparison, the largest genome-wide association study to date for vascular dementia contains just 8,702 cases, and identified just one associated locus near the APOE gene^4^. The comparatively low number of vascular dementia cases studied may be due, in part, to the restriction of cases to a “pure” vascular dementia phenotype, excluding individuals with co-occurring neuropathologies such as amyloid plaques or Lewy bodies. This not only limits statistical power to identify risk loci, but also reduces clinical relevance, given that more than 70% of dementia cases show mixed pathology at post-mortem^1^. New approaches are therefore needed to characterise the biological processes underlying cerebrovascular disease and their contribution to vascular dementia.

Several in vivo neuroimaging markers of cerebrovascular disease are routinely used to quantify disease burden and inform diagnosis and prognosis, including white matter hyperintensity volume, mean diffusivity, fractional anisotropy, regional perivascular space burden and lifetime brain atrophy (LBA)^5^. Neuropathological hallmarks of cerebrovascular disease, including arteriolosclerosis, atherosclerosis, gross and micro-infarcts, and cerebral amyloid angiopathy, provide measures of disease burden at post-mortem^6^. Together, these phenotypes capture different manifestations of cerebrovascular disease across the disease continuum and may represent intermediate markers of the pathological processes that contribute to vascular dementia. However, while these measures are widely used in clinical and research settings, the extent to which they reflect shared underlying biological mechanisms remains unclear.

GWASs of individual neuroimaging^6–9^ and neuropathological markers of cerebrovascular disease have identified a growing number of associated loci. Emerging evidence implicates pathways involved in blood pressure regulation and the matrisome, a network of extracellular matrix proteins that contribute to vascular integrity and tissue structure^6–9^. However, it remains unclear whether these markers reflect a common underlying genetic liability to cerebrovascular disease, or the extent to which their genetic architectures are shared or distinct. Establishing the pattern of shared genetic influences across these phenotypes may provide a more powerful and biologically informative route to understanding the mechanisms that contribute to vascular dementia, than studying any individual marker in isolation.

Genomic structural equation modelling (Genomic SEM) enables the characterisation of shared and trait-specific genetic variance across genetically correlated traits through the estimation of latent genetic factors^10^. By modelling common genetic influences, Genomic SEM can improve power for gene discovery while simultaneously providing insight into the biological structure underlying complex phenotypes. In this study, we applied Genomic SEM to a range of in vivo and neuropathological markers of cerebrovascular disease to identify their shared genetic architecture, test whether they capture a common cerebrovascular disease liability, discover novel genomic risk loci, and investigate biological pathways that may contribute to cerebrovascular disease.

## Results

### Multivariate Genetic Architecture of Cerebrovascular Disease

We aimed to include all available in vivo, clinical and neuropathological markers that plausibly capture cerebrovascular disease burden and for which European ancestry GWAS summary statistics were publicly available. Microbleeds were excluded because no GWAS restricted to European ancestry was available. All post-mortem neuropathological markers (arteriosclerosis, atherosclerosis, gross- and micro-infarcts and cerebral amyloid angiopathy), as well as perivascular space burden in the basal ganglia, were excluded due to insufficiently precise SNP-based heritability estimates (heritability Z-statistic <4, which can cause instability in linkage disequilibrium score regression (LDSC)-based analyses such as Genomic SEM^11^. This highlights the current lack of adequately powered genetic studies of neuropathologically defined cerebrovascular disease, despite such measures being considered the gold standard for post-mortem assessment^12^. The cerebrovascular disease markers initially considered, their GWAS characteristics and reasons for exclusion are detailed in Supplementary Table S1, with SNP-based heritability estimates provided in Supplementary Table S2.

### Genetic Overlap Between Cerebrovascular Disease Markers

Figure 1 depicts genetic correlations between each pair of observed cerebrovascular disease markers estimated using LDSC (Online Methods). SNP-based heritability estimates and pairwise genetic correlations for the eight traits retained in the final Genomic SEM model are provided in Supplementary Tables S2 and S3, respectively. As expected, the strongest genetic correlation was observed between mean diffusivity (MD) and fractional anisotropy (FA) (r₉ = −0.80, SE = 0.11), consistent with both traits indexing white matter microstructural integrity, whereby disruption of structural barriers to water diffusion typically results in increased MD and reduced FA^8^. Moderate positive genetic correlations were observed between white matter hyperintensities (WMH) and MD, WMH and ischemic stroke, and between intracerebral hemorrhage (ICH) and both ischemic stroke and intracranial aneurysm (ICA). By contrast, LBA showed consistently weak genetic correlations with all other cerebrovascular disease markers (all r_g_ <0.2), suggesting limited shared genetic architecture. The weakest genetic correlation was observed between MD and hippocampal perivascular space burden (HPVS) (r_g_≈0.0, SE=0.11).

**Figure 1.**
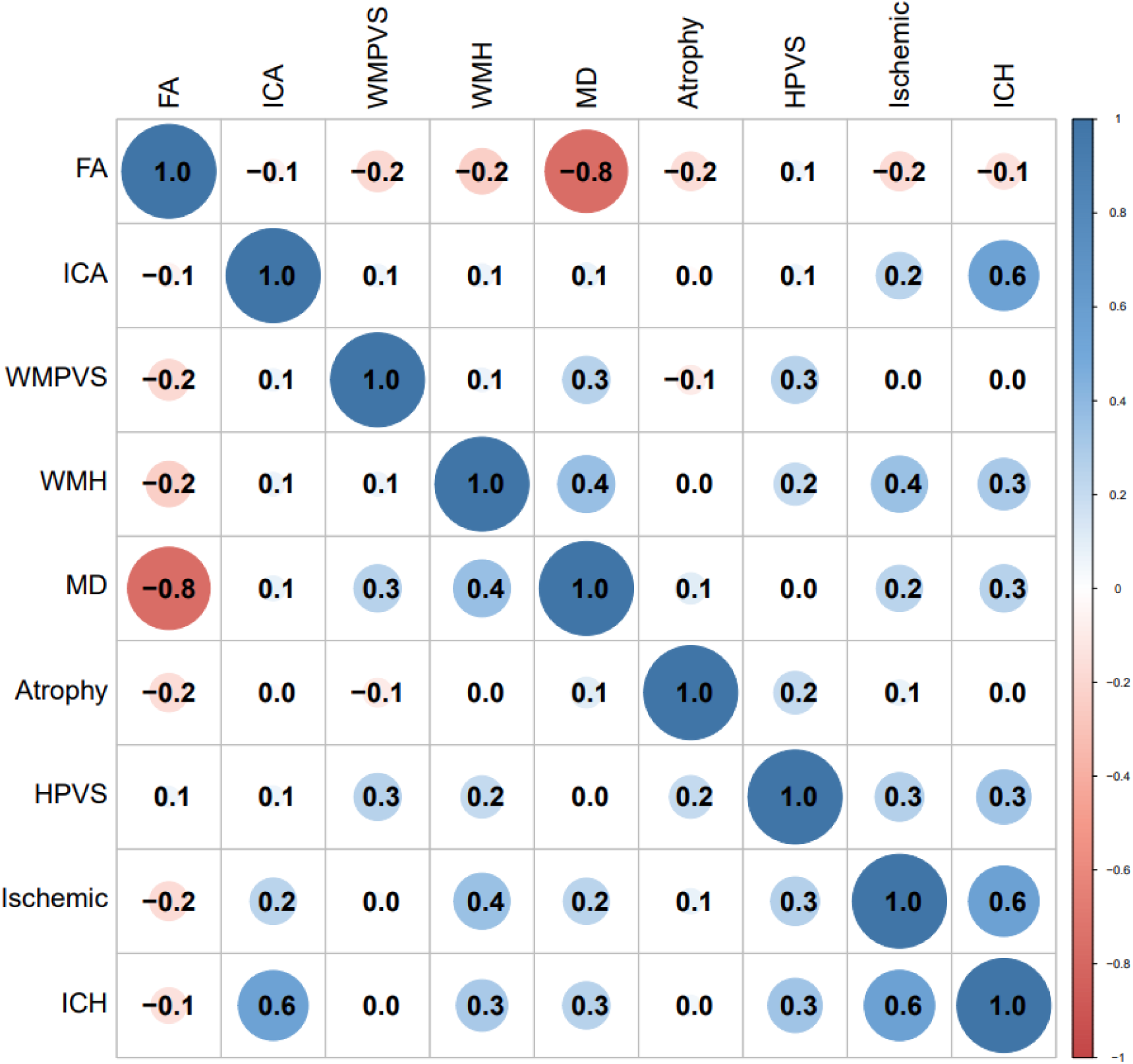
Genetic correlation matrix of cerebrovascular disease markers estimated using LD score regression. Blue indicates positive genetic correlations and red indicates negative genetic correlations, with circle size and colour intensity reflecting the magnitude of the correlation. FA, fractional anisotropy; ICA, intracranial aneurysm; WMPVS, white matter perivascular space burden; WMH, white matter hyperintensity volume; MD, mean diffusivity; Atrophy, lifetime brain atrophy; HPVS, hippocampal perivascular space burden; Ischemic, ischaemic stroke; ICH, intracerebral haemorrhage.

### Genomic Structural Equation Model

Genomic SEM was used to model the genome-wide genetic overlap between cerebrovascular disease markers using GWAS summary statistics (Online Methods). We conducted a combination of exploratory and confirmatory factor analyses (EFA and CFA, respectively) to identify the best-fitting model. Details of the exploratory factor loadings and factor selection criteria for the eight retained traits are provided in Supplementary Tables S4a and S4b, respectively. In the EFA, the Kaiser criterion, acceleration factor and optimal coordinates methods supported four-, two- and two-factor solutions, respectively, suggesting that the shared genetic architecture of cerebrovascular disease markers was better represented by multiple latent factors than by a single common factor. However, in the four-factor model, only one trait (MD) loaded meaningfully onto the first factor, and LBA showed low loadings across all factors (<0.23). Similarly, in the three-factor model, only LBA loaded onto the third factor, and this loading was low (0.21). In the two-factor model, LBA also showed minimal loading onto either factor (<0.08) and was therefore excluded from subsequent Genomic SEM analyses. The consistently weak loadings of LBA suggest that genetic liability to brain atrophy may represent a relatively non-specific marker of cerebrovascular disease burden, potentially reflecting a broader range of neurodegenerative processes beyond those attributable to cerebrovascular pathology^5^. As LBA appeared to drive the need for an additional third factor, and the two-factor model estimated in all autosomes provided good fit to the data (Comparatife Fit Index = 0.91; standardised root mean squared residual = 0.09; Supplementary Table S5), we selected the two-factor solution based on both statistical criteria and interpretability.

The two latent factors were moderately genetically correlated (r₉ = 0.42), indicating that they capture partially overlapping but distinct components of cerebrovascular disease liability. Standardised factor loadings and the estimated correlation between the latent factors are presented in Figure 2 and Supplementary Table S6. Factor 1 (microvascular) was predominantly characterised by MRI markers of white matter integrity and cerebral small vessel disease, including mean diffusivity, fractional anisotropy, white matter hyperintensity burden and white matter perivascular space burden. We therefore interpreted this factor as representing microvascular structure and function. Factor 2 (macrovascular) was characterised primarily by clinical cerebrovascular events, including ischemic stroke and intracerebral haemorrhage, alongside intracranial aneurysm and hippocampal perivascular space burden. We interpreted this factor as representing macrovascular structure and function, capturing genetic liability to clinically overt cerebrovascular disease.

**Figure 2:**
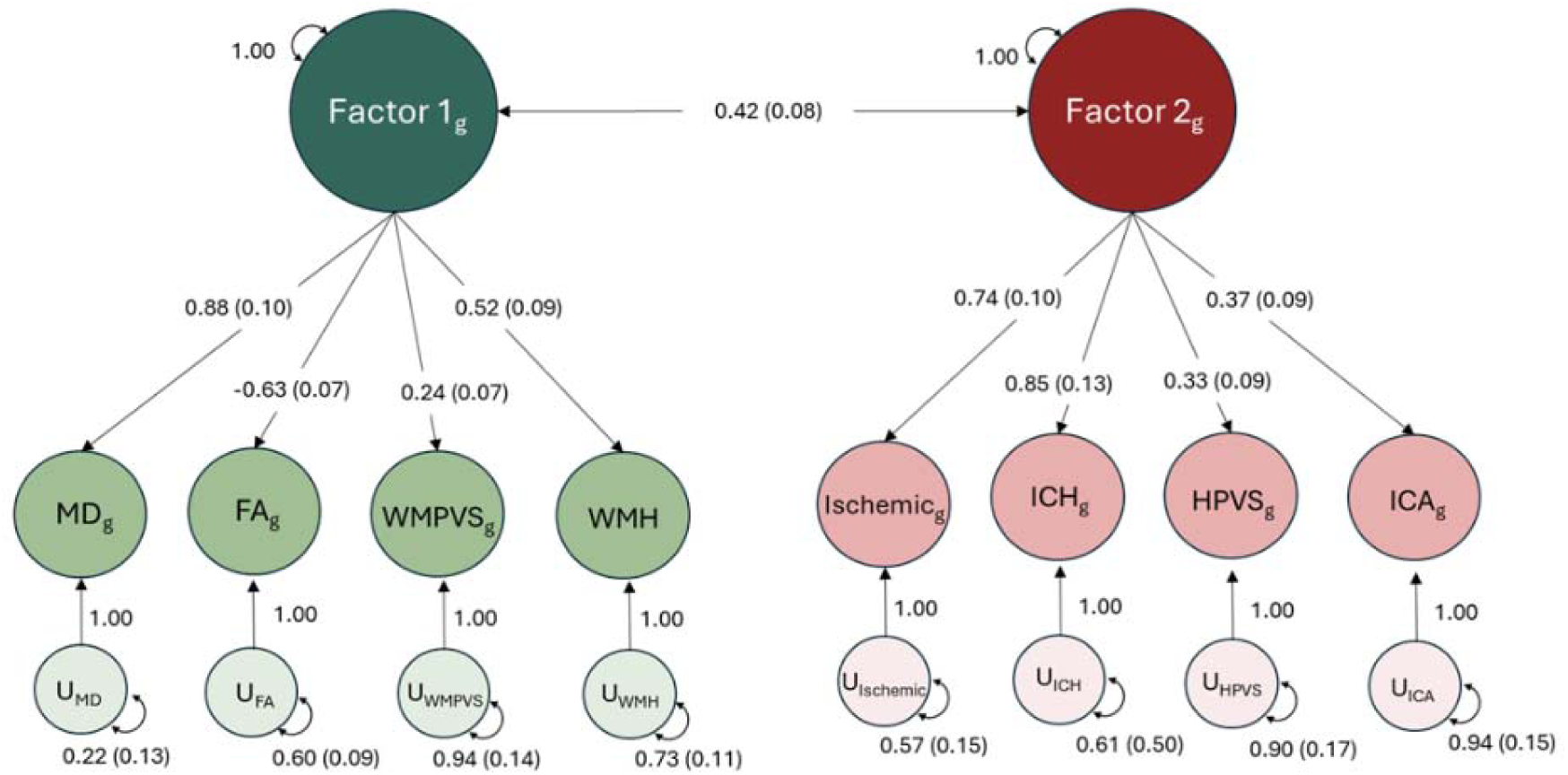
Path diagram for a two-factor confirmatory factor analysis model. Dark-colour circles represent latent (unobserved) constructs. Mid-shade circles represent the measured genetic variance of each observed trait included in the model. The light-colour circles labelled with ‘U’ represent the unique residual variance of each observed trait that is not explained by the latent factors. Single headed arrows represent regression coefficients from the independent variable to the dependent variable. The curved two-headed arrow between the two factors represents the inter-factor correlation. Two-headed arrows connecting a variable to itself represent the variance of a trait. WMH - White Matter Hyperintensities; MD – Mean diffusivity; FA, Fractional Anisotropy; WMPVS – White Matter Perivascular Space Burden; HPVS – Hippocampal Perivascular Space Burden; ICA – Intracranial Aneurysm; ICH – Intracerebral Hemorrhage; Ischemic – Ischemic stroke.

### Multivariate GWAS

Multivariate GWAS of the two latent factors was conducted to estimate SNP-specific effects on each latent factor (Online Methods). We identified 17 and 20 independent SNPs exhibiting significant heterogeneity (Q_SNP_; P < 2.5 × 10⁻⁸) for Factor 1 (microvascular) and Factor 2 (macrovascular), respectively. To minimise the influence of heterogeneous genetic effects, we excluded all SNPs exhibiting significant heterogeneity and all variants within 1 Mb upstream or downstream of these SNPs. This resulted in the exclusion of 41,168 and 45,796 variants from the GWAS of Factor 1 (microvascular) and Factor 2 (macrovascular), respectively. Eight independent loci were associated with Factor 1 (microvascular) and one independent locus with Factor 2 (macrovascular) at genome-wide significance (P < 5 × 10⁻⁸). A further eight and three independent variants reached suggestive significance for Factor 1 (microvascular) and Factor 2 (macrovascular), respectively (P < 5 × 10⁻⁷). All nine independent genome-wide significant associations remained significant after applying a Bonferroni correction for testing two latent factors (P < 2.5 × 10⁻⁸), consistent with the significance threshold used for the Q_SNP_ analyses. Manhattan plots and QQ plots for Factor 1 (microvascular) and Factor 2 (macrovascular) are shown in Figures 3a and 3b, respectively. GWAS QQ plots of the two factors showed little evidence of genomic inflation (λ = 1.07 for Factor 1 (microvascular) and λ = 1.08 for Factor 2 (macrovascular)). The expected sample sizes were 41,866 for Factor 1 (microvascular) and 773,265 for Factor 2 (macrovascular). The substantially larger expected sample size for Factor 2 (macrovascular) reflects the inclusion of large clinical cerebrovascular disease GWAS with greater statistical power. A summary of the multivariate GWAS results and Q_SNP_-based exclusions is provided in Supplementary Table S7. Independent genome-wide significant and suggestive associations are detailed in Supplementary Table S9.

**Figure 3.**
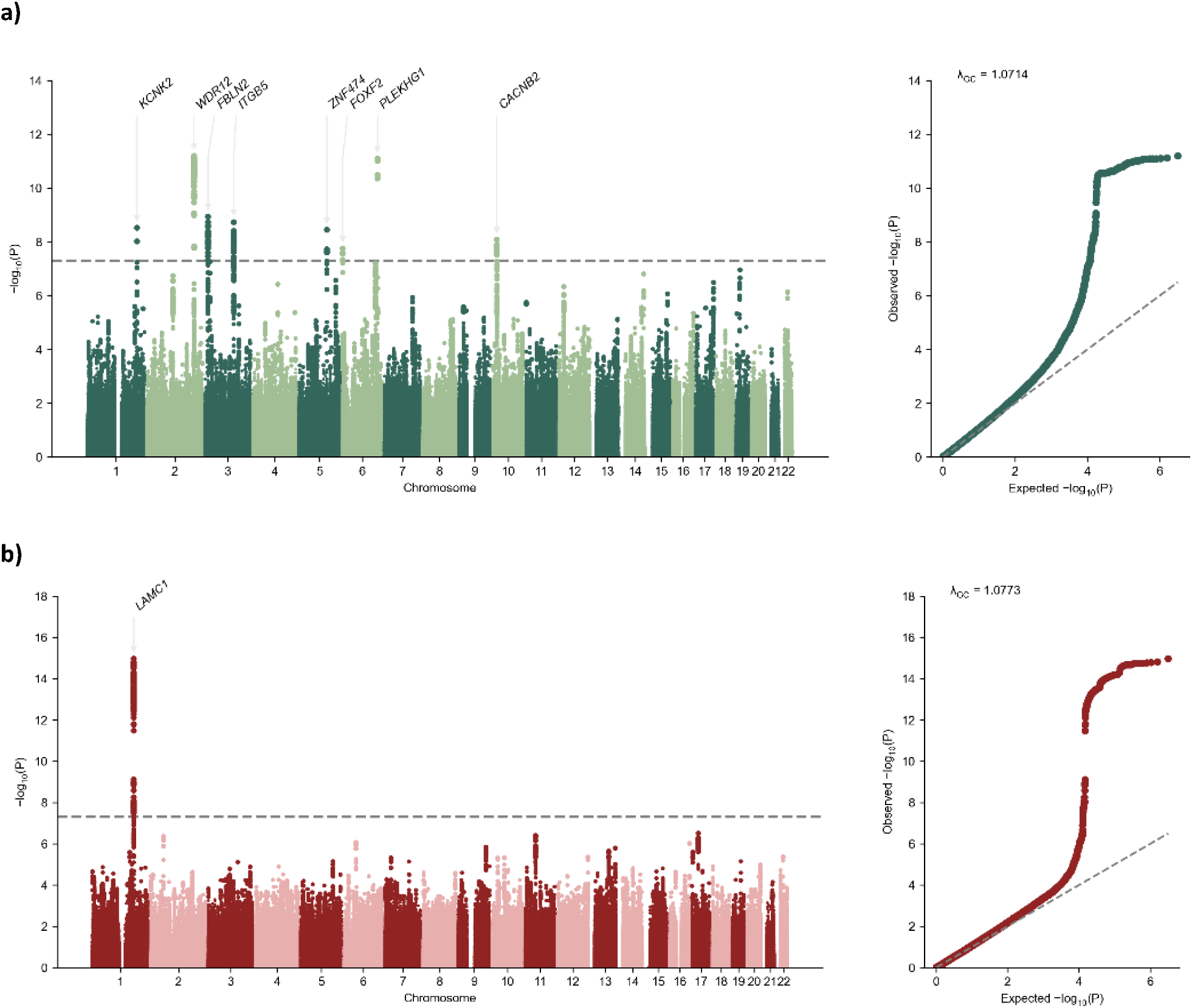
Manhattan and QQ plots of the multivariate GWAS of the two latent cerebrovascular disease factors following Q_SNP_-based pruning. Panel (a) shows Factor 1 (microvascular) and panel (b) shows Factor 2 (macrovascular). The horizontal dashed line in each Manhattan plot indicates the genome-wide significance threshold (P = 5 × 10⁻⁸). Genome-wide significant loci are annotated with their corresponding gene labels. Genomic inflation factors (λGC) are shown in the QQ plots.

Supplementary Table S10 shows the lead SNP look-up results for Factor 1 (microvascular) and Factor 2 (macrovascular) in each of the univariate cerebrovascular disease marker GWASs. Notably, several lead loci showed evidence of association across multiple constituent phenotypes, supporting the hypothesis that common genetic mechanisms contribute to diverse manifestations of cerebrovascular disease. Of the eight loci associated with Factor 1 (microvascular), two (rs12524544 and rs10764440) appeared to represent novel associations that had not previously been reported at genome-wide significance for any of the included cerebrovascular disease phenotypes. However, rs12524544 was associated with both WMPVS (white matter perivascular spaces) and ischaemic stroke at borderline significance. One Factor 1 (microvascular) SNP was previously associated with FA (rs6722332), one with HPVS (rs10494988), three with WMH (rs6722332, rs2303655 and rs6940540) and three with WMPVS (rs10494988, rs4478060 and rs2035264). The Factor 2 (macrovascular) lead SNP (rs11582514) was previously associated with HPVS at genome-wide significance.

### Gene prioritisation and annotation

We used FUMA and MAGMA to map each locus onto potentially causal genes and to functionally annotate genomic loci. METASCAPE was used to perform functional enrichment analysis of the genes mapped to each latent factor and to identify drugs targeting proteins encoded by the mapped genes (Online Methods).

### Factor 1 (microvascular)

FUMA mapped 19 genes to the eight genome-wide significant loci identified for Factor 1 (microvascular) (Supplementary Table S11). Of these, seven genes (UMPS, CACNB2, WDR12, NBEAL1, ITGB5, ICA1L and CARF) were also significant in MAGMA gene-based analyses and were therefore prioritised (Supplementary Table S12; Table 1). All seven genes additionally showed evidence in FUMA of both positional and eQTL mapping, with eQTL mapping observed in vascular structures such as the aorta, tibial artery, atrial appendage of heart and left ventricle of the heart, and various brain regions including the cerebellum, frontal cortex, hippocampus, occipital cortex, putamen, thalamus, white matter, temporal cortex, basal ganglia nucleus accumbens and the amygdala. There was no evidence of chromatin interactions for any of the seven genes. Functional enrichment analysis using METASCAPE was conducted on all 19 FUMA-mapped genes and identified nominal evidence of enrichment in biological processes relating to sensory organ development, RAC1 GTPase signalling, muscle contraction, modulation of chemical synaptic transmission and actin filament-based processes (Supplementary Table S13). DrugBank annotations in METASCAPE linked *CACNB2* to several calcium channel blockers and dronedarone, and UMPS to 6-hydroxyuridine-5′-phosphate (Table 1). Collectively, the prioritised genes implicate pathways involved in vascular integrity, ion transport, extracellular matrix regulation and neuronal signalling, consistent with mechanisms influencing cerebral small vessel disease and white matter health.

**Table 1:**
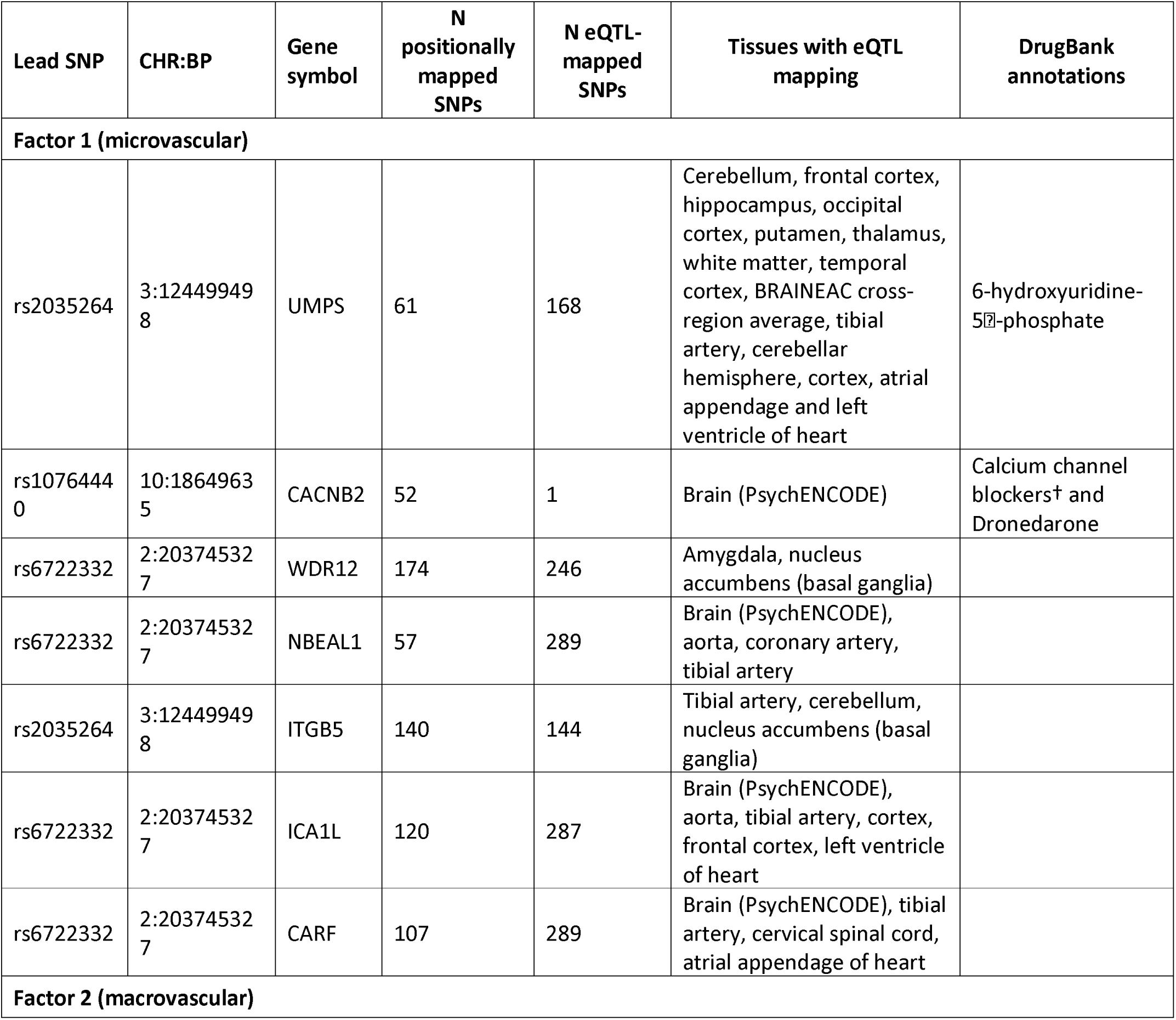
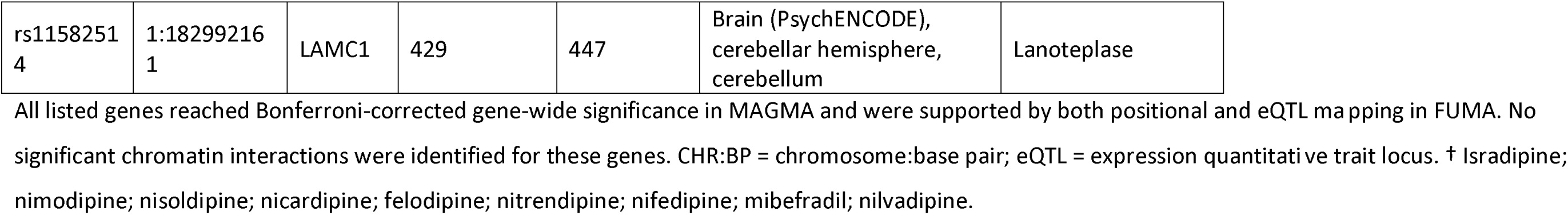
Genes prioritised through combined FUMA and MAGMA analyses of the two latent cerebrovascular disease factors.

| **Lead SNP** | **CHR:BP** | **Gene symbol** | **N positionally mapped SNPs** | **N eQTL-mapped SNPs** | **Tissues with eQTL mapping** | **DrugBank annotations** |
|---|---|---|---|---|---|---|
| **Factor 1 (microvascular)** |  |  |  |  |  |  |
| rs2035264 | 3:124499498 | UMPS | 61 | 168 | Cerebellum, frontal cortex, hippocampus, occipital cortex, putamen, thalamus, white matter, temporal cortex, BRAINEAC cross-region average, tibial artery, cerebellar hemisphere, cortex, atrial appendage and left ventricle of heart | 6-hydroxyuridine-5′-phosphate |
| rs10764440 | 10:18649635 | CACNB2 | 52 | 1 | Brain (PsychENCODE) | Calcium channel blockers† and Dronedarone |
| rs6722332 | 2:203745327 | WDR12 | 174 | 246 | Amygdala, nucleus accumbens (basal ganglia) |  |
| rs6722332 | 2:203745327 | NBEAL1 | 57 | 289 | Brain (PsychENCODE), aorta, coronary artery, tibial artery |  |
| rs2035264 | 3:124499498 | ITGB5 | 140 | 144 | Tibial artery, cerebellum, nucleus accumbens (basal ganglia) |  |
| rs6722332 | 2:203745327 | ICA1L | 120 | 287 | Brain (PsychENCODE), aorta, tibial artery, cortex, frontal cortex, left ventricle of heart |  |
| rs6722332 | 2:203745327 | CARF | 107 | 289 | Brain (PsychENCODE), tibial artery, cervical spinal cord, atrial appendage of heart |  |
| **Factor 2 (macrovascular)** |  |  |  |  |  |  |
| rs11582514 | 1:182992161 | LAMC1 | 429 | 447 | Brain (PsychENCODE), cerebellar hemisphere, cerebellum | Lanoteplase |

All listed genes reached Bonferroni-corrected gene-wide significance in MAGMA and were supported by both positional and eQTL mapping in FUMA. No significant chromatin interactions were identified for these genes. CHR:BP = chromosome:base pair; eQTL = expression quantitative trait locus. † Isradipine; nimodipine; nisoldipine; nicardipine; felodipine; nitrendipine; nifedipine; mibefradil; nilvadipine.

### Factor 2 (macrovascular)

FUMA mapped four genes to the genome-wide significant locus identified for Factor 2 (macrovascular), of which LAMC1 was also significant in MAGMA gene-based analyses and was therefore prioritised (Table 1). Evidence of eQTL mapping was observed in brain tissue (PsychENCODE), the cerebellum and cerebellar hemisphere. No chromatin interactions were identified for LAMC1. DrugBank annotations in METASCAPE linked LAMC1 to lanoteplase, a fibrinolytic agent. Functional enrichment analysis using METASCAPE did not identify any enriched pathways among the four mapped genes for Factor 2 (macrovascular), although the small number of genes limited the power of this analysis. The prioritisation of LAMC1 is notable given its established role in basement membrane structure and vascular integrity, supporting its potential relevance to cerebrovascular disease.

### Characterisation of the latent factors using Mendelian randomisation

To further characterise the latent factors and investigate their potential relevance to the aetiology of dementia, we conducted two-sample Mendelian randomisation (MR) analyses to examine the potential causal effects of established cerebrovascular disease risk factors on each latent factor, and of the latent factors on dementia risk and cognitive function (Online Methods). The inverse variance weighted (IVW) method was used as the primary MR estimator, with complementary sensitivity analyses conducted to assess the robustness of findings to violations of the instrumental variable assumptions. All genetic instruments had F statistics greater than 10, indicating adequate instrument strength^14^ (Supplementary Tables S15 and S16). There was evidence that genetically predicted higher systolic and diastolic blood pressure were associated with greater liability to both latent factors. Genetic liability to lower educational attainment was additionally associated with greater liability to Factor 2 (macrovascular). There was weaker evidence of associations of smoking initiation, heart failure and atrial fibrillation with Factor 2 (macrovascular) (Figure 4; Supplementary Table S15). There was little evidence of associations of the remaining risk factors with either latent factor (Figure 4A; Supplementary Table S15).

**Figure 4.**
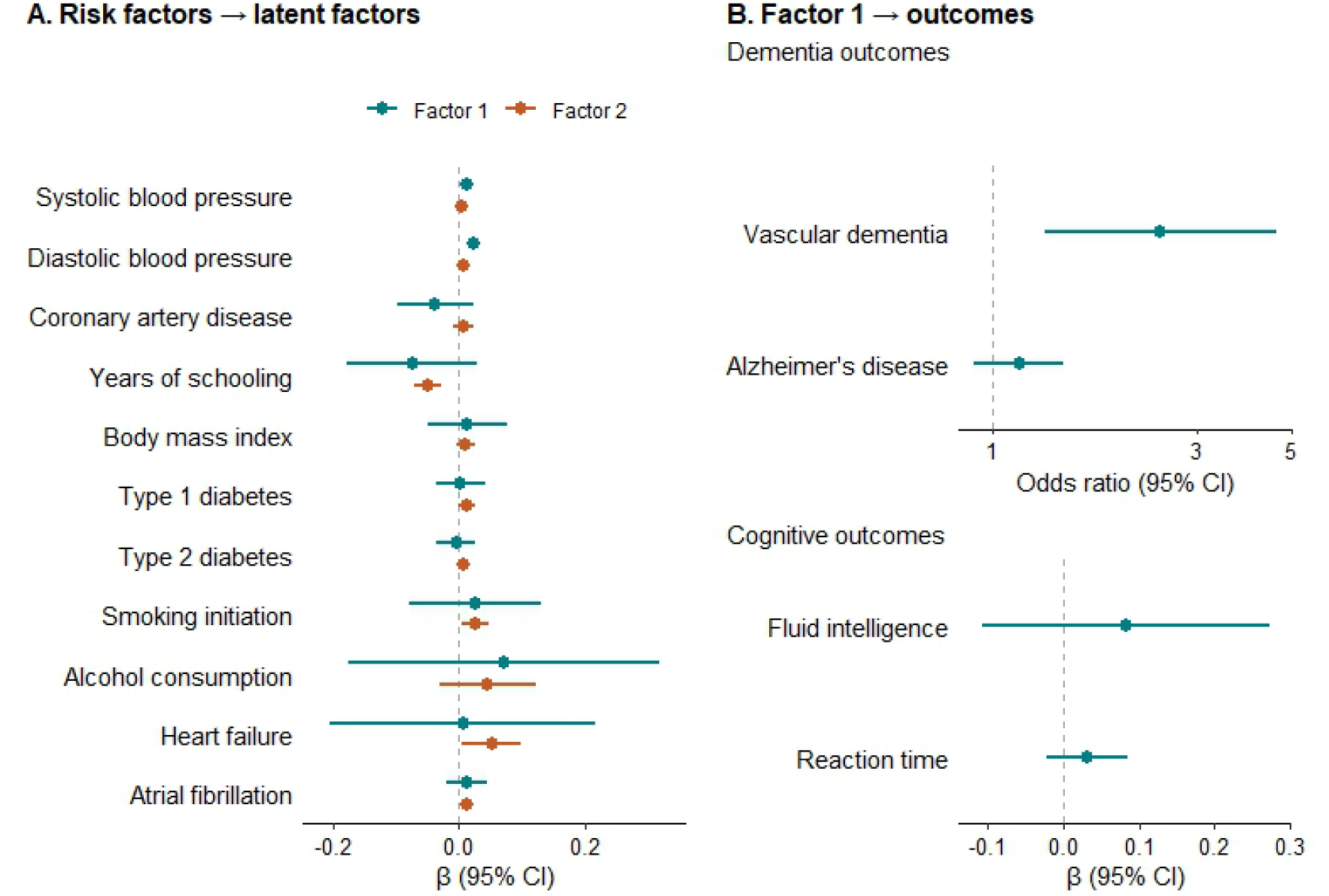
Mendelian randomisation analyses of latent cerebrovascular disease liability. (A) Estimated effects of established cerebrovascular disease risk factors on the two latent factors. (B) Estimated effects of genetic liability to Factor 1 (microvascular) on dementia risk and cognitive outcomes. Point estimates and 95% confidence intervals were obtained using the inverse variance weighted method. Estimates for Factor 1 (microvascular) are shown in teal and estimates for Factor 2 (macrovascular) are shown in orange. Vertical dashed lines represent the null effect (β = 0 or OR = 1). Effect estimates in panel A are expressed relative to the units of the respective exposure GWAS and are not directly comparable across exposures. Full results, including sensitivity analyses and exploratory Wald ratio estimates for Factor 2 (macrovascular) as an exposure, are provided in Supplementary Tables S15 and S16.

To investigate the potential downstream consequences of genetic liability to cerebrovascular disease captured by the latent factors, we examined associations with vascular dementia, Alzheimer’s disease, fluid intelligence and reaction time. Primary MR analyses treating the latent factors as exposures were restricted to Factor 1 (microvascular), as only one independent genome-wide significant genetic instrument was available for Factor 2 (macrovascular), limiting assessment of instrument validity. Exploratory MR estimates for Factor 2 (macrovascular), obtained using the Wald ratio method, are provided in Supplementary Table S16 and should be interpreted with caution. Genetic liability to Factor 1 (microvascular) was associated with increased risk of vascular dementia (IVW OR = 2.47, 95% CI 1.32–4.62, P = 0.0048). Effect estimates were directionally consistent across sensitivity analyses, with a similar estimate obtained using the weighted median method (OR = 2.42, 95% CI 1.27–4.63, P = 0.0074). The primary IVW estimate provided little evidence of an association of Factor 1 (microvascular) with Alzheimer’s disease (OR = 1.15, 95% CI 0.90–1.46, P = 0.26), although the MR Egger estimate was larger and there was substantial between-instrument heterogeneity (Supplementary Table S16). There was little evidence of associations with fluid intelligence or reaction time (both P > 0.1). Exploratory single-SNP MR suggested an association of Factor 2 (macrovascular) with Alzheimer’s disease (OR = 4.33, 95% CI 1.78–10.57, P = 0.0013). Subsequent colocalisation at the LAMC1 locus provided limited evidence of a shared causal variant (PP.H4 = 0.35) or distinct causal variants (PP.H3 = 0.14), with the greatest posterior probability assigned to association with Factor 2 only (PP.H1 = 0.51). Results were similar using a wider regional window but sensitive to the prior probability of a shared causal variant (Supplementary Table S17). Full MR results, including sensitivity analyses, are provided in Supplementary Tables S15 and S16, with the primary estimates presented in Figure 4.

## Discussion

We present the first multivariate genome-wide association study of cerebrovascular disease and demonstrate the utility of Genomic SEM for capturing shared genetic variance across multiple cerebrovascular disease markers. We identified two novel latent constructs that broadly reflect genetic liability to microvascular and macrovascular cerebrovascular disease processes. These factors exhibit distinct genetic architectures and implicate different biological mechanisms, with Mendelian randomisation analyses supporting a potential causal contribution of the microvascular factor to vascular dementia risk. Whilst elevated blood pressure was implicated in both factors, additional evidence of associations with genetic liability to heart failure, atrial fibrillation, smoking initiation and lower educational attainment was observed for the macrovascular factor, further supporting the biological distinction between the two latent constructs. Our findings suggest that modelling shared genetic influences across cerebrovascular disease markers may provide complementary biological insights into the aetiology of vascular dementia beyond those obtained from studying individual markers or clinical diagnoses in isolation.

Factor 1 (microvascular) we identified was characterised by strong loadings from white matter hyperintensity volume, mean diffusivity, fractional anisotropy and, to a lesser extent, white matter perivascular space burden. Although these phenotypes are frequently studied in isolation, all are recognised neuroimaging markers of cerebral small vessel disease^15^, which is associated with cognitive impairment, dementia and increased stroke risk ^15,16^. White matter hyperintensities and enlarged perivascular spaces form part of the original and updated STRIVE neuroimaging criteria for cerebral small vessel disease^15,17^ and are thought to reflect chronic vascular injury, endothelial dysfunction and impaired perivascular clearance pathways^17,18^. Diffusion tensor imaging measures, including mean diffusivity and fractional anisotropy, have similarly emerged as sensitive markers of white matter microstructural damage and may detect tissue injury that precedes the development of overt lesions visible on conventional MRI^19,20^. Our findings provide empirical genetic support for the overlapping disease processes captured by these neuroimaging phenotypes, quantifying their contributions to a shared dimension of microvascular cerebrovascular disease liability. The biological relevance of this shared genetic architecture is further supported by the prioritised genes identified for Factor 1 (microvascular), which collectively implicate mechanisms involving vascular integrity, ion transport, extracellular matrix regulation and neuronal signalling.

Unlike the microvascular factor, Factor 2 (macrovascular) we identified was characterised primarily by clinically overt cerebrovascular disease phenotypes, including ischaemic stroke, intracerebral haemorrhage and intracranial aneurysm, together with hippocampal perivascular space burden. Increasing evidence suggests that these traits share biological mechanisms related to vascular integrity, extracellular matrix remodelling and vessel wall fragility. For example, genome-wide association studies of stroke, intracranial aneurysm and intracerebral haemorrhage have implicated biological pathways involved in vascular function, vessel wall maintenance and extracellular matrix organisation, suggesting that disruption of vascular integrity may represent a shared mechanism across these conditions ^9,21,22^. This interpretation is supported by our prioritisation of *LAMC1* through both MAGMA and FUMA analyses, with eQTL mapping providing additional evidence linking this locus to LAMC1 expression in brain tissue, including the cerebellum and cerebellar hemisphere. *LAMC1* encodes laminin subunit gamma-1, a major structural component of the vascular basement membrane that surrounds and supports blood vessels^13^. Dysfunction of the basement membrane has been implicated in vascular remodelling, vessel fragility and blood-brain barrier disruption^23^. Notably, a recent integrative multi-omics analysis of intracerebral haemorrhage identified *LAMC1* as a candidate susceptibility gene, with genetically predicted lower *LAMC1* expression associated with increased haemorrhage risk. Experimental overexpression of *LAMC1* in a mouse model of intracerebral haemorrhage also preserved blood–brain barrier integrity and improved neurological outcomes, providing further evidence of its role in maintaining neurovascular integrity^24^. Together, these findings suggest that Factor 2 (macrovascular) may capture shared genetic liability to cerebrovascular disease processes involving vascular structural integrity, which are partially distinct from the microvascular processes represented by Factor 1 (microvascular). However, although we interpret these factors as broadly reflecting microvascular and macrovascular disease processes, this distinction is not absolute. Several phenotypes contributing to Factor 2 (macrovascular), particularly intracerebral haemorrhage and ischaemic stroke, can arise from small vessel pathology^23^. The factor labels should therefore be interpreted as reflecting the predominant characteristics of their constituent phenotypes rather than a strict anatomical distinction between small and large vessel disease.

Although Factor 1 (microvascular) and Factor 2 (macrovascular) show distinct genetic architectures, they remain moderately genetically correlated (r = 0.42), indicating that microvascular and macrovascular cerebrovascular disease share some underlying biological determinants. This finding argues against a single unified cerebrovascular disease process, but also suggests that these pathways cannot be considered entirely distinct. Instead, cerebrovascular disease may be best conceptualised as a collection of related vascular pathologies that arise from both shared and pathway-specific genetic influences. Such a model may help explain the frequent coexistence of different forms of cerebrovascular pathology within individuals with vascular cognitive impairment and dementia^1^.

A major challenge in vascular dementia genetics is that clinically diagnosed vascular dementia represents a heterogeneous endpoint arising from multiple underlying cerebrovascular pathologies, which often coexist with other dementia-related pathologies, such as Alzheimer’s disease and Lewy body pathology^1^. GWAS have largely focused on relatively narrow definitions of vascular dementia, limiting sample sizes and statistical power for genetic discovery. Consequently, few genetic associations have been identified for clinically diagnosed vascular dementia^4^, in contrast to the substantial progress made in Alzheimer’s disease genetics^3^. By modelling neuroimaging and clinical markers that capture different manifestations of cerebrovascular disease, we identified two biologically interpretable dimensions of cerebrovascular disease liability and genetic associations not previously identified at genome-wide significance in the constituent univariate GWAS. Moreover, Mendelian randomisation analyses supported a potential causal contribution of the microvascular factor to vascular dementia risk. Our findings therefore highlight the value of multivariate endophenotype-based approaches as a complementary strategy to traditional case-control GWAS, particularly for diseases characterised by substantial underlying pathological heterogeneity. Although exploratory single-SNP MR suggested an association of Factor 2 (macrovascular) with Alzheimer’s disease, colocalisation was inconclusive and horizontal pleiotropy could not be excluded. Clinically defined Alzheimer’s disease may also capture individuals with mixed underlying pathologies^1^. The imprecision of the vascular dementia estimate for Factor 2 precludes conclusions about differential effects across dementia subtypes.

A notable limitation of this study was our inability to include neuropathological markers of cerebrovascular disease, including arteriolosclerosis, atherosclerosis, cerebral amyloid angiopathy and infarct burden, due to insufficient SNP-based heritability estimates which are required for stable Genomic SEM analysis. Such measures are often regarded as the gold standard indicators of cerebrovascular pathology and are more proximal to the underlying disease process than neuroimaging markers^12^. However, their exclusion highlights an important gap in current cerebrovascular disease genetics research, where many of the pathological processes most directly implicated in vascular dementia remain substantially underpowered relative to neuroimaging and clinical phenotypes. It is possible that additional dimensions of cerebrovascular disease liability were not captured by the latent factors identified here as a result of their omission. As larger neuropathology GWAS become available, future studies will be able to determine whether the genetic architecture identified in the present study extends to post-mortem measures of cerebrovascular disease, and whether additional biologically distinct cerebrovascular disease processes contribute to vascular dementia risk. Lifetime brain atrophy was excluded from the final model because it did not load meaningfully onto either latent factor. This may reflect the non-specific nature of brain volume loss over the life course, which can arise from a wide range of developmental, vascular, neurodegenerative and ageing-related processes^5^. Our findings suggest that lifetime brain atrophy captures genetic influences extending beyond the cerebrovascular disease processes represented by the two latent factors.

Our study has several strengths. To our knowledge, it represents the first application of Genomic SEM to cerebrovascular disease and incorporates a diverse range of neuroimaging and clinical cerebrovascular phenotypes spanning both subclinical and clinically overt disease. By integrating information across complementary markers of cerebrovascular disease, we were able to move beyond individual phenotypes and investigate the shared genetic architecture underpinning multiple manifestations of cerebrovascular disease. Further strengths include the integration of multiple downstream analytical approaches, including gene prioritisation and Mendelian randomisation, which provided convergent evidence supporting the biological and clinical relevance of the identified latent factors. Several limitations should also be considered in addition to the previously noted omission of potentially important variables. First, the GWAS contributing to the Genomic SEM model were restricted to individuals of European ancestry, limiting the generalisability of our findings to other populations. Second, although we used odd and even chromosomes to create pseudo-independent discovery and validation datasets, external replication datasets were not available for all included traits. Third, as discussed above, currently available neuropathology GWAS remain underpowered, limiting our ability to capture the full spectrum of cerebrovascular disease pathology. Fourth, only one independent genome-wide significant genetic instrument was available for the macrovascular factor, limiting our ability to robustly investigate its potential causal contribution to vascular dementia and other cognitive outcomes using Mendelian randomisation. Potential participant overlap between exposure and outcome GWAS, particularly through UK Biobank, could bias two-sample MR estimates, however, in the prescence of strong instruments, bias due to sample overlap is minimal^25^. Lastly, functional enrichment analyses were exploratory given the small gene lists.

In conclusion, vascular dementia may be better understood not as a single disorder, but as the clinical consequence of multiple underlying cerebrovascular disease processes. By moving beyond diagnostic categories and modelling shared genetic influences across complementary cerebrovascular disease markers, we identified distinct microvascular and macrovascular dimensions of disease liability. Our findings provide a new framework for studying the biology of cerebrovascular disease, and suggest that understanding the processes that drive vascular dementia diagnoses, rather than the diagnosis alone, may be key to advancing vascular dementia genetics.

## Online Materials and Methods

### Cerebrovascular disease markers

We sought to identify in vivo neuroimaging and clinical markers of cerebrovascular disease for which publicly available genome-wide association study (GWAS) summary statistics were available. Neuroimaging phenotypes included white matter hyperintensity (WMH) volume (adjusted for total intracranial volume (ICV)), mean diffusivity (MD), fractional anisotropy (FA), perivascular space burden in the white matter (WMPVS), hippocampus (HPVS) and basal ganglia (BGPVS) (all adjusted for ICV), and brain atrophy. Clinical cerebrovascular disease phenotypes included ischaemic stroke, intracerebral haemorrhage (ICH) and intracranial aneurysm (ICA). Details of the GWAS contributing to this study, including sample sizes, ancestry and contributing cohorts, are provided in Supplementary Table S1. Full details regarding the acquisition, processing and definition of these phenotypes are provided in the original GWAS publications. Briefly, WMHs are brain white matter lesions that are hyperintense on brain magnetic resonance imaging (MRI) and form part of the spectrum of cerebral small vessel disease associated with cognitive impairment^26,27^. Higher MD and lower FA are established MRI markers of reduced white matter microstructural integrity and have been associated with cerebral small vessel disease and cognitive impairment.^28,29^ Enlarged perivascular spaces are an emerging MRI marker of cerebral small vessel disease, reflecting cerebrospinal fluid-filled cavities that surround small penetrating cerebral vessels and correspond with extensions of the subarachnoid space.¹⁰⍰¹¹ Brain atrophy reflects a loss of brain tissue volume and may arise from both vascular and neurodegenerative processes^5^. Ischaemic stroke results from disruption of cerebral blood supply due to vascular occlusion^21^, whereas ICH results from the rupture of cerebral blood vessels and subsequent bleeding into the brain parenchyma^22^. Intracranial aneurysms are localised dilatations of cerebral arteries arising from structural weakening of the vessel wall^22^.

### Data

We used publicly available summary statistics from European ancestry GWAS of neuroimaging and clinical markers of cerebrovascular disease. Characteristics of the GWAS datasets contributing to the final eight-trait Genomic SEM model are provided in Supplementary Table S1. Pre-established protocols for linkage disequilibrium (LD) score regression and genomic SEM were used to quality control all included summary statistics^30–33^. Given that the aim of this study was to characterise shared genetic architecture across traits, we preferentially selected GWAS summary statistics that had not been adjusted for heritable covariates that may lie on the causal pathway to cerebrovascular disease (e.g. hypertension) where possible. Adjustment for heritable covariates can bias genetic effect estimates by removing shared biological pathways and may also introduce collider bias^34^. Several neuroimaging phenotypes were adjusted for intracranial volume (ICV) in the original GWAS, which is standard practice in neuroimaging to account for interindividual differences in head size^35^. Non-ICV-adjusted summary statistics were not available.

### SNP-based heritability and genetic correlation estimation

The SNP-based heritability of each trait and pairwise genetic correlations were estimated using linkage disequilibrium score regression (LDSC) implemented in the GenomicSEM R package^10,32^. Publicly available LD scores and weights were computed from 1000 Genomes Phase 3 European data, restricted to Hapmap 3 SNPs, with the major histocompatibility complex (MHC) region removed due to complex LD^31^. The univariate SNP-based heritability of each trait was examined to ensure heritability Z-statistics were above four^31^, as low heritability can lead to unstable parameter estimates in Genomic SEM^33^. Traits with heritability Z-statistics <4 were excluded prior to genomic factor analysis. Heritability estimates are expressed on the observed and liability scales for continuous and binary traits, respectively. Heritability estimates and genetic correlations for the eight retained traits are reported in Supplementary Tables S2 and S3, respectively. For binary traits, liability-scale heritability estimates were calculated using the population prevalence assumptions reported in the original GWAS publications. As these GWAS were conducted in population-based cohorts rather than case-enriched samples, substantial ascertainment bias was not expected. For GWAS meta-analyses, we calculated the sum of effective sample size to adjust for differences in ascertainment across cohorts, as this provides a more reliable heritability estimate^36^. Genetic correlations were estimated between all pairs of traits to ensure that there was enough intercorrelation for genomic SEM to be valid, and to ensure no traits were highly multicollinear (i.e. correlations above 90%), which has been shown to cause bias in model specification^37^. Prior to running LDSC regression, each of the GWAS summary statistic datasets were uniformly formatted and quality controlled using the munge function in the GenomicSEM R package. This included removing SNPs with a minor allele frequency (MAF) below 0.01 and an imputation score (INFO) below 0.9, restricting GWAS SNPs to HapMap 3 SNPs, and aligning all GWAS effects to the same reference allele. Multivariable LDSC produces a sampling covariance matrix which includes both the sampling variances of the estimates on the diagonal, and the sampling dependencies on the off diagonal, that can arise due to participant sample overlap. The sampling covariance matrix is estimated directly from the GWAS data and allows genomic SEM to generate estimates for traits with varying levels of precision (e.g., with varying participant sample sizes) and varying and/or unknown levels of sample overlap^10^.

### Genomic factor analysis

Genomic factor analyses were performed in R version 4.2.1 using the GenomicSEM package. Given the underlying structure of genetic covariance between our included traits was unknown, we first assessed model fit in a genomic exploratory factor analysis (EFA) with promax rotation, for models allowing for 1 to 4 factors. Promax rotation was used because the pairwise LD score regression analyses indicated moderate to high levels of genetic correlation between most traits, making it unlikely that factors would be uncorrelated. To aid factor selection, we examined eigenvalues using the Kaiser criterion, acceleration factor and optimal coordinates methods^38^. Although the Kaiser criterion suggested up to four factors, both the acceleration factor and optimal coordinates methods supported a two-factor solution. The two-factor solution was therefore taken forward because it showed superior interpretability and model fit, whereas solutions with additional factors resulted in factors defined by a single trait. We then tested model fit in a genomic confirmatory factor analysis (CFA). Traits with standardized loadings <0.20 across all factors were considered to contribute minimally to the latent structure and were excluded from subsequent CFA models. Model fit is usually examined in an independent dataset to avoid model overfitting^39^. However, due to there being no replication GWAS datasets for all of our traits, we created pseudo-independent datasets by performing the EFA in odd chromosomes, and the CFA in even chromosomes.

The Akaike Information Criteria (AIC) was used as the primary measure of model fit (where models which minimized the AIC were preferred). Standardized root-mean square residual (SRMR) <0.10 and Comparative Fit Index (CFI) >0.9 were also used as markers of acceptable model fit^40,41^. We then measured overall genome-wide model fit of the best fitting model using data from all autosomes. All models were run using diagonally weighted least squares (DWLS) estimation which accounts for differences in GWAS sample size and is more accurate for modelling binary traits^33,42^. All model parameters are reported as standardized values (i.e. they represent genetic correlation coefficients rather than covariances). Standardised factor loadings quantify the strength and direction of the relationship between each observed trait’s genetic component and the latent genetic factor.

### Multivariate genome-wide association analysis

The *GenomicSEM R* package was then used to conduct a multivariate GWAS of each factor identified by our best fitting model. Multivariate GWAS is conducted by adding each SNP into the model as an observed predictor of each latent factor^10^. Prior to multivariate GWAS, summary statistics for each trait were harmonised and standardised using the sumstats function in the GenomicSEM R package. Effect alleles were aligned across datasets, and SNP effect estimates and standard errors were transformed to a common scale, accounting for differences in the measurement scale of continuous and binary phenotypes. Total sample sizes were specified for continuous traits and the sum of effective sample sizes across contributing cohorts was specified for binary traits. SNPs with a minor allele frequency below 0.01 or an imputation quality score below 0.6 were excluded, as were insertion–deletion variants.

The standardized GWAS data and LDSC results are used as input for the multivariate GWAS of the cerebrovascular disease factors, using the userGWAS function in the *GenomicSEM R* package. The genome-wide factor loadings and the factor correlations were fixed for all SNPs. This improves computational efficiency and model interpretability because the SNP-specific estimates are scaled according to the same measurement model across all SNPs (as opposed to the entire model being re-estimated for each SNP)^43^. We removed SNPs requiring substantial smoothing during covariance matrix estimation, defined as an absolute change in the SNP effect estimate Z-statistic of >1.96 before and after smoothing, as well as SNPs that generated warnings relating to negative variances or non-positive definite covariance matrices^43^.

Q_SNP_ statistics were then estimated for each SNP using the closed-form Q_SNP_ estimator^44^. Q_SNP_ is a measure of SNP-level heterogeneity and assesses whether the effects of a SNP on the observed traits are consistent with its effect operating through the latent factor. Larger values indicate greater evidence against the null hypothesis that the SNP acts entirely through the latent factor. A Bonferroni-corrected genome-wide significance threshold of P ≤ 2.5 × 10⁻⁸ was applied to account for testing two latent factors. Independent associations exhibiting significant heterogeneity were identified using LD clumping based on Q_SNP_ P-values, with R² < 0.001 and a 10 Mb window, using a European ancestry LD reference panel. GWAS results were pruned to exclude significant Q_SNP_ variants and all SNPs within 1 Mb upstream or downstream of these variants. Details of variant exclusions and significant Q_SNP_ associations are provided in Supplementary Tables S7 and S8, respectively. Independent genome-wide significant SNPs were identified using LD clumping implemented in the TwoSampleMR R package, with P < 5 × 10⁻⁸, R² < 0.001 and a 10 Mb window, using a European ancestry LD reference panel. Independent suggestive associations were identified using a significance threshold of P < 5 × 10⁻⁷ and the same LD clumping parameters. Independent genome-wide significant and suggestive associations are reported in Supplementary Table S9. Independent genome-wide significant loci identified for each factor were also looked up in each of the individual trait GWAS summary statistics to examine overlap (Supplementary Table S10). Once the Q_SNP_ signal had been pruned from the latent factor summary statistics, we estimated the expected sample size (N̂) of each latent factor using the approach described by Mallard et al^45^. Following recommendations by Mallard et al., only SNPs with minor allele frequencies (MAF) between 10% and 40% were included, as these provide more stable estimates of expected sample size. The expected sample size reflects the amount of error-free genetic signal captured by a latent factor and therefore provides an indication of power for downstream genetic analyses.

FUMA v1.5.2^46^ was used to identify genomic risk loci for each latent factor using the Q_SNP_-pruned GWAS summary statistics and default parameters. Independent significant SNPs were defined as genome-wide significant SNPs (P < 5 × 10⁻⁸) that were independent of one another at R² < 0.6. Lead SNPs were defined as a subset of independent significant SNPs that were independent of one another at R² < 0.1. Genomic risk loci were defined based on the boundaries of SNPs in LD (R² ≥ 0.6) with independent significant SNPs, using the 1000 Genomes Phase 3 European ancestry reference panel. Genomic regions located within 250 kilobases (kb) of one another were merged into a single genomic risk locus.

### Gene prioritization and functional annotation

The SNP2GENE function in FUMA v1.5.2^46^ was applied to map potentially causal genes to each locus and to functionally annotate genomic loci by integrating our results with external datasets. We also conducted gene-based testing in MAGMA v1.08^47^. Thus, in total, we used four methods to prioritise potentially causal genes associated with each latent factor and to identify associated biological pathways: (i) the MAGMA genome-wide gene-based test, (ii) positional mapping of SNPs to genes, (iii) identifying whether SNPs acted as expression quantitative trait loci (eQTLs) in tissues available through the GTEx v8, BRAINEAC and PsychENCODE resources implemented in FUMA^48–50^, and (iv) identifying significant chromatin interactions using Hi-C datasets implemented within FUMA. Positional mapping used a 10 kb window, and chromatin interaction mapping used neural progenitor cell Hi-C data (FDR threshold 10⁻⁶). Brain eQTL datasets were selected for both factors; GTEx arterial (aorta, coronary and tibial artery) and cardiac (atrial appendage and left ventricle) datasets were additionally selected for Factor 1 (microvascular), but not Factor 2 (macrovascular). Consequently, tissue mapping results are not directly comparable between factors. Genes reaching Bonferroni-corrected gene-wide significance in MAGMA and supported by at least two of the three FUMA mapping approaches were further prioritised. METASCAPE was used^51^ for exploratory functional enrichment analysis of all FUMA-mapped genes (19 for Factor 1 (microvascular) and four for Factor 2 (macrovascular)), rather than restricting analyses to genes prioritised by both FUMA and MAGMA. METASCAPE was also used to obtain DrugBank annotations^52^. Enrichment results were interpreted at the nominal level. Full results of the FUMA, MAGMA and METASCAPE analyses are provided in Supplementary Tables S11, S12 and S13, respectively.

### Characterisation of the latent factors using Mendelian randomisation

Two-sample Mendelian randomisation (MR) analyses were conducted to investigate the potential causal effects of established and putative cerebrovascular disease risk factors on the latent factors identified through Genomic SEM. Risk factors examined were systolic blood pressure, diastolic blood pressure, body mass index, coronary artery disease, smoking initiation, alcohol consumption, type 1 and type 2 diabetes, heart failure, atrial fibrillation, and educational attainment. We additionally examined the potential causal effects of the latent cerebrovascular disease factors on vascular dementia, Alzheimer’s disease, fluid intelligence and reaction time. Vascular dementia summary statistics were obtained from MEGAVCID^4^. Primary analyses were focused on Factor 1 (microvascular), for which eight independent genome-wide significant genetic instruments were available. As only one independent genome-wide significant SNP was identified for Factor 2 (macrovascular), analyses for this factor were limited to exploratory Wald ratio estimates, precluding assessment of between-instrument heterogeneity and sensitivity analyses requiring multiple genetic instruments. Genetic instruments for established risk factors were obtained using genome-wide significant (P < 5 × 10⁻⁸), LD-clumped variants from OpenGWAS using the ieugwasr package^53^. Clumping used a European ancestry reference panel, R² < 0.001 and a 10 Mb window. For the latent factors, instruments were the independent genome-wide significant variants identified in the Q_SNP_-pruned GWAS described above. Exposure and outcome alleles were harmonised using TwoSampleMR (action = 2)^54^, using allele frequencies to resolve palindromic variants where possible and excluding ambiguous or incompatible variants. The primary estimator was inverse variance weighted MR; sensitivity estimators included MR Egger, weighted median, simple mode and weighted mode where sufficient instruments were available^55–57^. Cochran’s Q, the MR Egger intercept and leave-one-out analyses were used to assess heterogeneity, directional pleiotropy and influence of individual instruments, where applicable^54,55^. Binary outcome estimates were exponentiated to odds ratios. Instrument strength was assessed by calculating individual SNP F statistics as the squared ratio of the SNP–exposure effect estimate to its standard error^14^. Mean, median, minimum and maximum F statistics were calculated for each exposure–outcome combination using the genetic instruments retained following harmonisation. For Alzheimer’s disease, we used the European ancestry case-control GWAS of Uffelmann et al. (2026), excluding proxy cases and 23andMe participants, without specifically excluding UK Biobank. Details of the GWAS datasets are provided in Supplementary Table S14, with instrument counts and instrument strength reported in Supplementary Tables S15 and S16. To investigate the exploratory association of Factor 2 (macrovascular) with Alzheimer’s disease, we performed Bayesian colocalisation using the coloc R package (version 5.2.3)^58^ for variants within 500 kb of rs11582514 (GRCh37). Variants from the Q_SNP_-pruned Factor 2 GWAS and the Alzheimer’s disease GWAS were matched by genomic position and allele pair. The analysis assumed at most one causal variant per trait within the region, with prior probabilities p1 = 10⁻⁴, p2 = 10⁻⁴ and p12 = 10⁻⁵. Prior effect-size standard deviations of 0.15 and 0.20 were used for Factor 2 (assuming unit phenotypic variance) and Alzheimer’s disease, respectively. Sensitivity analyses used a ±1 Mb window and p12 values of 10⁻⁶, 5 × 10⁻⁶ and 5 × 10⁻⁵ (Supplementary Table S17).

## Data and code availability

This study used previously published GWAS summary statistics. Dataset sources are listed in Supplementary Tables S1 and S14. Links to all code used to undertake the analyses are provided on github [*weblink*].

## Ethics

This study used previously published GWAS summary statistics, each of which had their own ethical approvals.

## Data Availability

All data are GWAS summary statistics which are publicly available and can be located by accessing the original GWAS papers documented in Table S1

https://www.nature.com/articles/s41588-020-00725-7

https://www.nature.com/articles/s41591-023-02268-w

https://www.nature.com/articles/s41588-024-01939-9

https://www.nature.com/articles/s41467-025-61978-6

https://www.neurology.org/doi/10.1212/WNL.0000000000010852

## Acknowledgments

We thank Dr Anna Furtjes for helpful comments on an early draft of the manuscript.

## Author contributions

ELA conceived and designed the study, conducted the genomic structural equation modelling analyses under the supervision of IF, performed the downstream functional annotation, Mendelian randomisation and colocalisation analyses, and wrote the first draft of the manuscript. IF provided methodological supervision and conducted the multivariate genome-wide association analyses of the two latent factors. VTB, TG, CM and AG contributed to the interpretation of the findings and critically revised the manuscript. All authors reviewed and approved the final manuscript.

